# Combined proton-photon treatment for prostate cancer with a horizontal fixed proton beamline

**DOI:** 10.64898/2026.12.15.26370512

**Authors:** Louise Marc, Krishna P Subedi, Alice Bondi, Gieri Candinas, Silvia Fabiano, Antony J Lomax, Jan Unkelbach

## Abstract

**Background:** Proton therapy is a limited resource, mainly due to the size and cost of the proton gantry. Treatment with a horizontal fixed proton beamline (FBL) may provide a route for more widespread installation of proton therapy facilities at reduced cost. Proton therapy in upright position represents one approach to make use of an FBL.

**Purpose:** In this work, we investigate combined proton-photon treatment (CPPT) as an alternative approach that makes use of an FBL. We consider an FBL integrated into a conventional photon treatment room equipped with a LINAC and a robotic treatment couch. This allows protons and photons to be delivered in the same fraction, using standard immobilization devices for treatment in lying position. Although proton beam angles are restricted to a coronal plane, photon beams may compensate for the restrictions in proton beam angles. The concept is investigated for three prostate cancer patients including elective nodal irradiation.

**Methods:** The optimal CPPT is determined through simultaneous optimization of intensity-modulated proton and photon beams based on their cumulative physical dose. A hybrid robust planning approach is used, applying a PTV margin for setup/motion uncertainty and a probabilistic approach for handling proton range uncertainties. Photon beams are selected evenly spaced in an axial plane, while protons are delivered using four beams in the coronal plane. The nodal clinical target volume includes the obturator, external, internal, and common iliac lymph node stations. Treatment planning aims at minimizing the dose to rectum, bladder and the integral dose to the normal tissue affected by the large elective volumes.

**Results:** Protons and photons in CPPT contribute approximately the same amount of dose to the target volume. The proton component results in an integral dose reduction in the healthy tissue for CPPT compared to a photon-only treatment by approximately 28%. Photons are mainly delivered through anterior and posterior beams, which are not deliverable with a horizontal FBL in lying position. In particular, photon beams are used to improve the conformity and robustness of the dose distribution of CPPT against proton range uncertainties at the interface of target volume and rectum. This improves treatment plan quality compared to proton-only treatment with an FBL.

**Conclusion:** CPPT with an FBL may make protons available to a larger patient population including prostate cancer patients. It may reduce normal tissue dose compared to photon-only treatment and may improve conformity and robustness compared to proton-only treatment with an FBL.

## Introduction

Proton therapy is a scarce resource. The number of proton therapy centers worldwide is in the order of 100, compared to more than 10000 linear accelerators (LINACs) worldwide which can deliver photon beam therapy and electron beam therapy ([1], [2]). Current proton therapy facilities have the capacity for treating less than 1% of the patients who receive radiotherapy [3]. Estimations suggest that far more radiotherapy patients might benefit from proton therapy than actually receive it [4]. This highlights the potential need to make proton therapy more widely available in radiotherapy [3].

It is therefore investigated how these limited proton therapy resources can be utilized optimally. This question has led to the normal tissue complication probability model-based approach for patient selection for proton therapy, which is used in several countries ([5],[6]). Other works address the question whether the overall benefit of limited proton resources could be further increased by delivering a subset of fractions with protons and the remaining fractions with photons, thereby distributing proton slots optimally over a larger group of patients ([7], [8]). Further works have developed methods to simultaneously optimize proton and photon fractions ([9], [10], [11], [12], [13], [14], [15]).

In another approach, it is investigated how the size and cost of a proton therapy facility could be reduced to make proton therapy available to more patients [16]. One of the main hurdles for a more widespread implementation of proton therapy facilities is the cost and size of the proton gantry. Therefore, it is investigated how patients could be treated with a fixed proton beamline (FBL). Substantial research and development is currently undertaken to treat patients with an FBL in upright position with the first commercial systems becoming available ([17], [18]). Nevertheless, practical experience remains to be gained regarding upright proton therapy, including challenges concerning treatment planning as well as advancements in technology and equipment design to better support upright positioning [19].

An alternative approach for utilizing an FBL has been proposed, which consists of installing an FBL in a conventional treatment room containing a photon radiotherapy device and a robotic couch for treatment in lying position [20]. This constellation would allow for combined proton-photon treatments (CPPT) where patients are treated with both modalities in the same fraction. This approach has been investigated for different tumor treatment sites, such as head and neck cancer, breast cancer and lung cancer ([20], [21], [22], [23]). It could be observed that these treatment sites, if treated with CPPT, could benefit from the advantages of both proton and photon therapy.

In this work, we evaluate the potential benefit of CPPT with an FBL for prostate cancer patients. Prostate cancer is one of the most common types of cancer among men worldwide [24]. Nowadays, radiotherapy is well established as one of the main treatment modalities for patients with prostate cancer [25]. The most common treatment technique is external beam radiotherapy with photons [26]. The role of proton therapy for prostate cancer is highly controversial. High level evidence for a benefit of proton therapy over photons is currently lacking [27]. This is in part because modern photon techniques such as volumetric modulated arc therapy (VMAT) achieve highly conformal dose distributions and allow treatments with low toxicity, especially for localized prostate cancer. However, in the context of advanced stage prostate cancer with treatment of pelvic lymph nodes, there is renewed interest in proton therapy. Proton therapy has the potential to reduce toxicity related to the integral dose for instance to the gastrointestinal tract due to large elective nodal target volumes. This is, for example, currently explored in a randomized Danish trial [28]. CPPT with an FBL may represent a promising approach to prostate cancer treatments. Proton beams may reduce the integral dose to the healthy tissue while the advantage of VMAT to achieve highly conformal dose distributions around the prostate might be maintained.

## Methods

### Treatment room design

In our work, we consider a treatment room containing a horizontal FBL, a standard LINAC for the photons and a robotic couch. This treatment room setup would allow patient treatment in lying position with both radiation modalities, protons and photons, within the same fraction. Through couch rotation, the proton beam direction can be varied in the coronal plane. The photon and proton beams considered in this work are intensity-modulated. In the following, intensity-modulated radiotherapy (IMRT) is called photon-only treatment and intensity-modulated proton therapy (IMPT) is called proton-only treatment.

### Patients

Three high-risk prostate cancer patients planned for elective irradiation of pelvic lymph nodes in supine position are investigated for CPPT with an FBL. For all patients, a boost volume is defined, in the following denoted as prostate clinical target volume, which contains the prostate and the seminal vesicles. The term clinical target volume is abbreviated in the following as CTV. Further, an intermediate risk CTV is defined, which represents a margin extension of the prostate CTV. The nodal CTV contains the electively irradiated pelvic lymph node stations (including obturator, external, internal, and common iliac nodes). The CTVs are extended by 5 mm for the definition of their respective planning target volume (PTV).

### Treatment planning goals

In our work, we assume that the proton-only treatment and the proton component of CPPT are delivered with 4 proton beams. More specifically, these proton beams are delivered in the coronal plane using a horizontal FBL, which provides proton beam directions corresponding to a gantry angle 90^∘^, and the couch angles 5^∘^, 175^∘^, 200^∘^ and 340^∘^. The photon-only treatment and the photon component of CPPT are delivered with 17 to 19 equispaced photon beams in the transverse plane, which approximates a full-arc VMAT treatment. The following goals are used for treatment planning:

• A prescribed dose of 57.75 Gy is delivered to the prostate PTV while penalizing an overdosage of more than 105% of the prescribed dose.

• A prescribed dose of 47 Gy is delivered to the intermediate risk PTV, by excluding the prostate PTV, while penalizing an overdosage of more than the prescription dose of the prostate PTV (57.75 Gy).

• A prescribed dose of 45 Gy is delivered to the nodal PTV while penalizing an overdosage of more than the prescription dose of the intermediate risk PTV (47 Gy).

• A linear dose fall-off from 45 Gy to 22.5 Gy is aimed for within a distance of 1 cm from the PTVs in the healthy tissue for dose conformity.

• The mean doses to the part of the rectum and of the bladder outside of the PTVs, and to the remaining healthy tissue, respectively, are minimized.

• Beyond the 1 cm dose conformity margin around the PTVs, dose above 22.5 Gy in the healthy tissue is penalized.

Further information concerning the planning objectives is included in Supporting material A.

### Robust treatment plan optimization for CPPT

Treatment planning of CPPT is performed by simultaneously optimizing photon and proton fluence maps based on their cumulative dose.

To achieve robustness against setup and proton range uncertainties, a hybrid robust planning method is applied [29]. Stochastic optimization is used for taking proton range uncertainties into account, whereas setup uncertainties are accounted for via isotropic 5 mm CTV-to-PTV margins. The robust treatment plan optimization problem for CPPT can be mathematically formulated as follows:

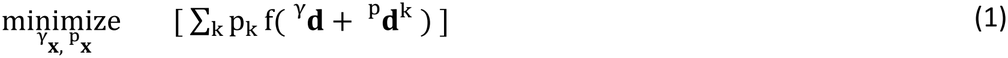

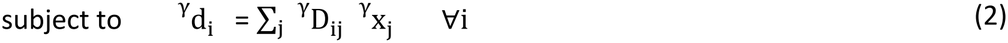

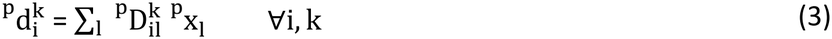

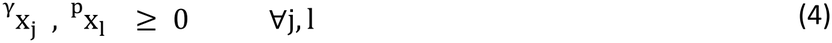

The objective function f is evaluated for the cumulative dose of protons ^p^d^k^ and photons ^γ^d for three proton range uncertainty scenarios k. Stochastic optimization minimizes the sum of the objective function values for all proton range uncertainty scenarios k weighted with an importance factor p_k_, where we choose p_k_ = 0.5 for the nominal scenario and p_k_ = 0.25 for the proton over- and undershoot scenario (Equation (1)). The fluence ^γ^x_j_ of a photon beamlet j and the fluence ^p^x_l_ of a proton pencil beam l are the optimization variables (Equation (4)). The photon dose ^γ^d_i_ and proton dose ^p^d^k^_i_ for a proton range uncertainty scenario k to a voxel i are calculated from the fluence via the dose-influence matrices (Equations (2) and (3)). The elements of the dose-influence matrices for photons ^γ^D_ij_ (representing the dose contribution of a photon beamlet j to a voxel i for unit intensities) and for protons ^p^D^k^_il_ (representing the dose contribution of a proton pencil beam l to a voxel i for a proton range uncertainty scenario k for unit intensities) are calculated with the open-source radiation treatment planning toolkit matRad [30]. We assume that the proton dose influence matrices include a constant relative biological effectiveness factor of 1.1 reflecting the current clinical practice. The scenarios of proton range overshoot and undershoot are modeled by downscaling and upscaling the relative stopping power by 3.5%. A more detailed definition of the objective function f can be found in Supporting material A.

### Robustness evaluation for setup uncertainties

In addition to proton range uncertainties, treatment plans are evaluated for setup uncertainties of 5 mm. We consider 6 setup uncertainty scenarios, which are simulated by shifting the isocenter to the left, right, posterior, anterior, superior and inferior direction. Thereby, a shift of the patient in the treatment room corresponds to the opposite direction compared to the shift of the isocenter within the patient. For instance, simulating an isocenter-shift of 5 mm to the left corresponds to a patient’s shift to the right. Robustness of target coverage is evaluated for the dose distributions within the CTVs, which are 5 mm contractions of their respective PTVs.

## Results

### CPPT for prostate cancer

We present a detailed analysis of patient 1 and subsequently summarize the results for two other patients. Figure 1 illustrates CPPT for patient 1 for an axial slice showing the high dose region (Figure 1 a-c), and another axial slice showing the nodal region (Figure 1 d-f). Protons and photons contribute in CPPT approximately the same amount of dose to all the PTVs taken together, with on average 49.2% and 50.8% of the dose delivered by photons and protons, respectively. This illustrates that proton beams in the coronal plane and photon beams in the axial plane have complementary advantages and both modalities are used in the optimal combination. By delivering parts of the dose with protons, the integral normal tissue dose can be reduced, which demonstrates the fundamental advantage of proton beams. Figure 1 illustrates where the use of photons is beneficial. In the high dose region around the prostate PTV, most of the dose is delivered by photon beams that are tangential to the interface of the rectum and prostate PTV (Figure 1c). This leads to a highly conformal dose distribution in this most critical region. In the nodal region, due to the shape of the nodal PTV, photon beams in anterior-posterior direction mainly deposit dose within the target volume whereas the volume of normal tissue in the entrance and exit region is small (Figure 1f). By combining anterior-posterior photon beams with left-right proton beams, conformal dose distributions are achieved along with low integral dose to the surrounding gastrointestinal tract.

**Figure 1:**
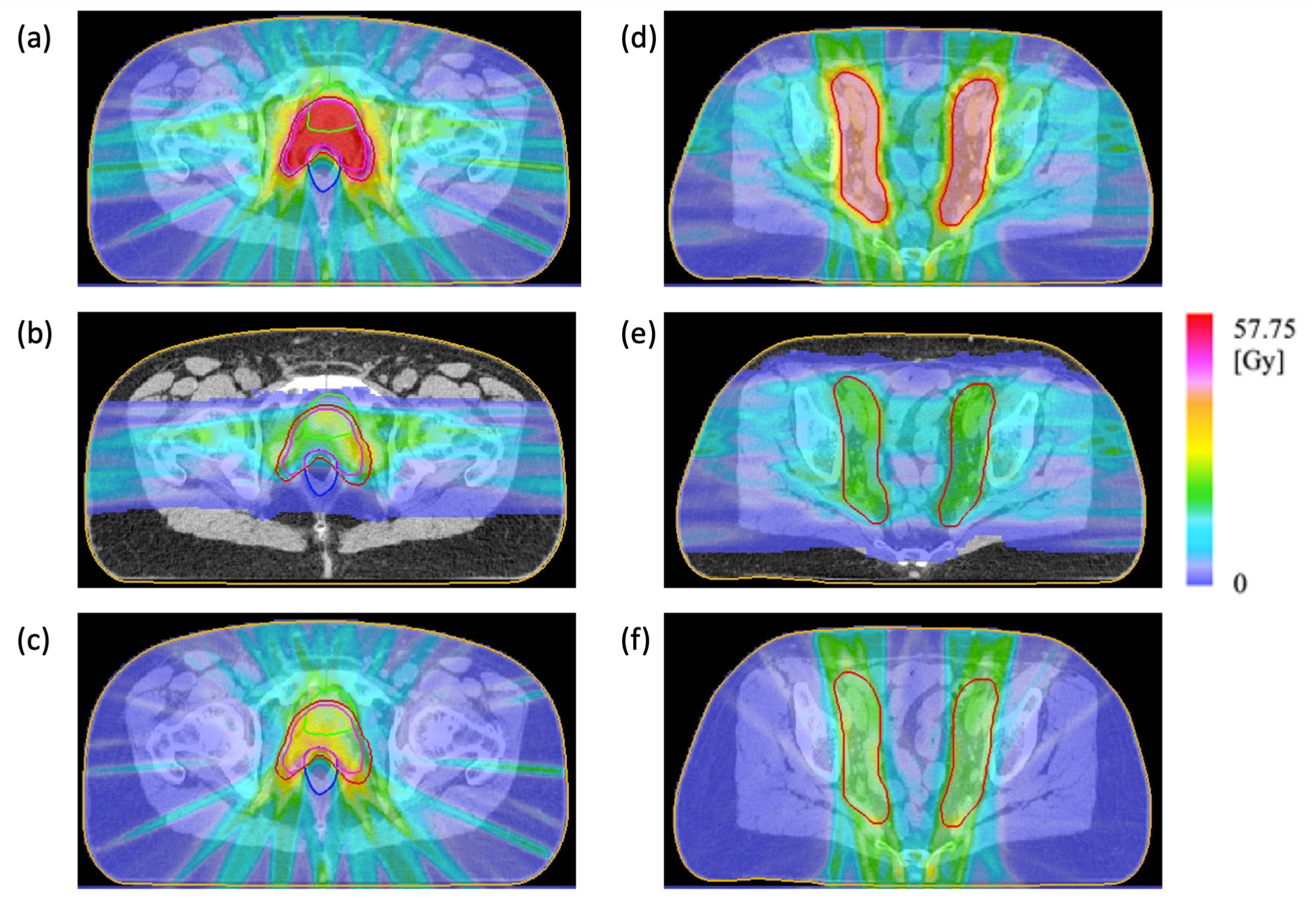
Illustration of CPPT for patient 1 for the nominal scenario in the high dose region (a-c) and the nodal region (d-f): total dose distribution (a, d), proton contribution (b, e) and photon contribution (c, f). The contoured structures are the prostate PTV (magenta), nodal PTV (red), bladder (green), rectum (blue) and body (orange).

### Comparison to photon-only and proton-only treatment for nominal scenario

CPPT is compared to photon-only treatment and proton-only treatment with an FBL. All treatment plans are optimized using the same objective function with the only difference that photon-only and proton-only treatment plans use only the respective subset of beams contained in the CPPT treatment plan.

A similar target coverage in the nominal scenario for all three treatment plans can be observed, as seen in the comparison of the dose-volume histograms (DVHs) in Figure 3a (solid lines) and more qualitatively in Figure 2 a-c.

**Figure 2:**
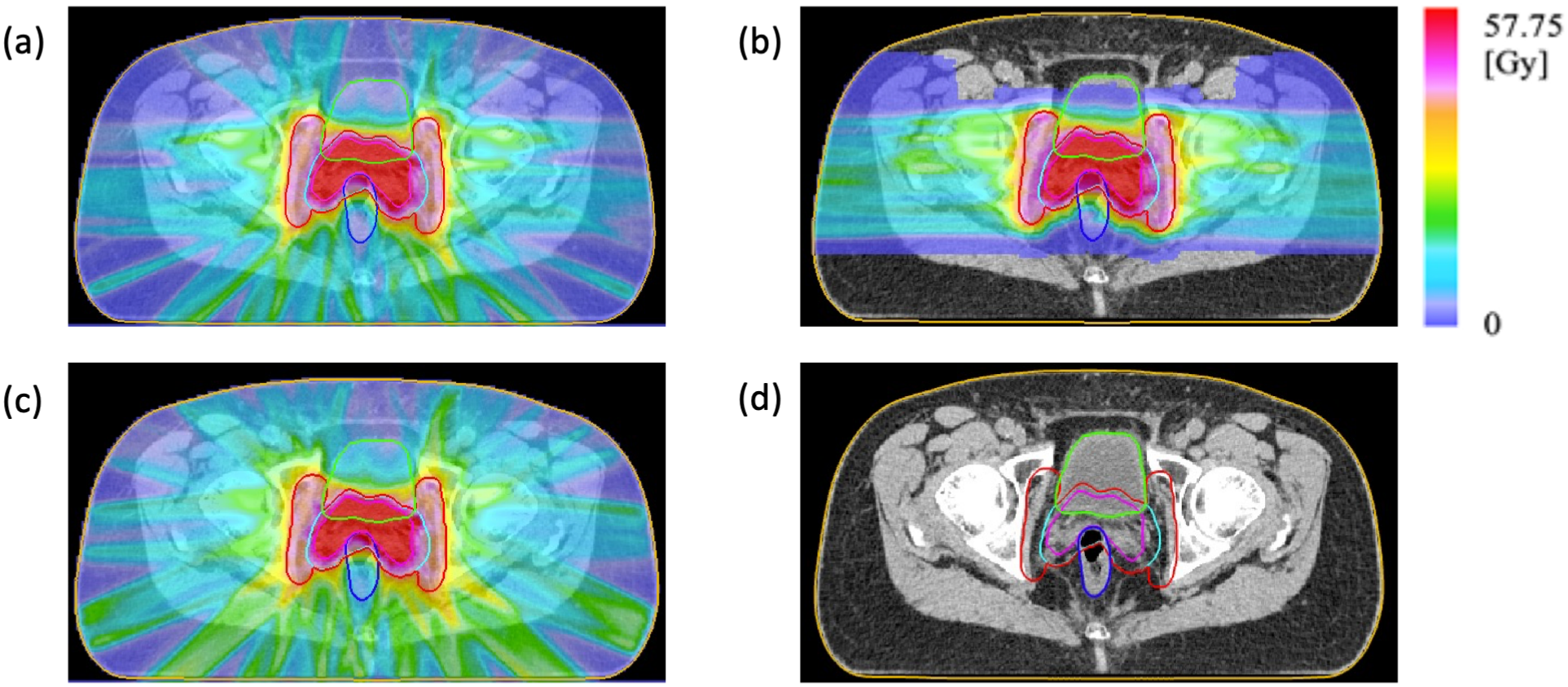
The dose distributions for CPPT (a), proton-only treatment (b) and photon-only treatment (c) are shown for patient 1 for the nominal scenario. The anatomy of patient 1 showing all 3 PTVs is depicted in (d). The contoured structures are the prostate PTV (magenta), intermediate risk PTV (iceblue), nodal PTV (red), bladder (green), rectum (blue) and body (orange).

**Figure 3:**
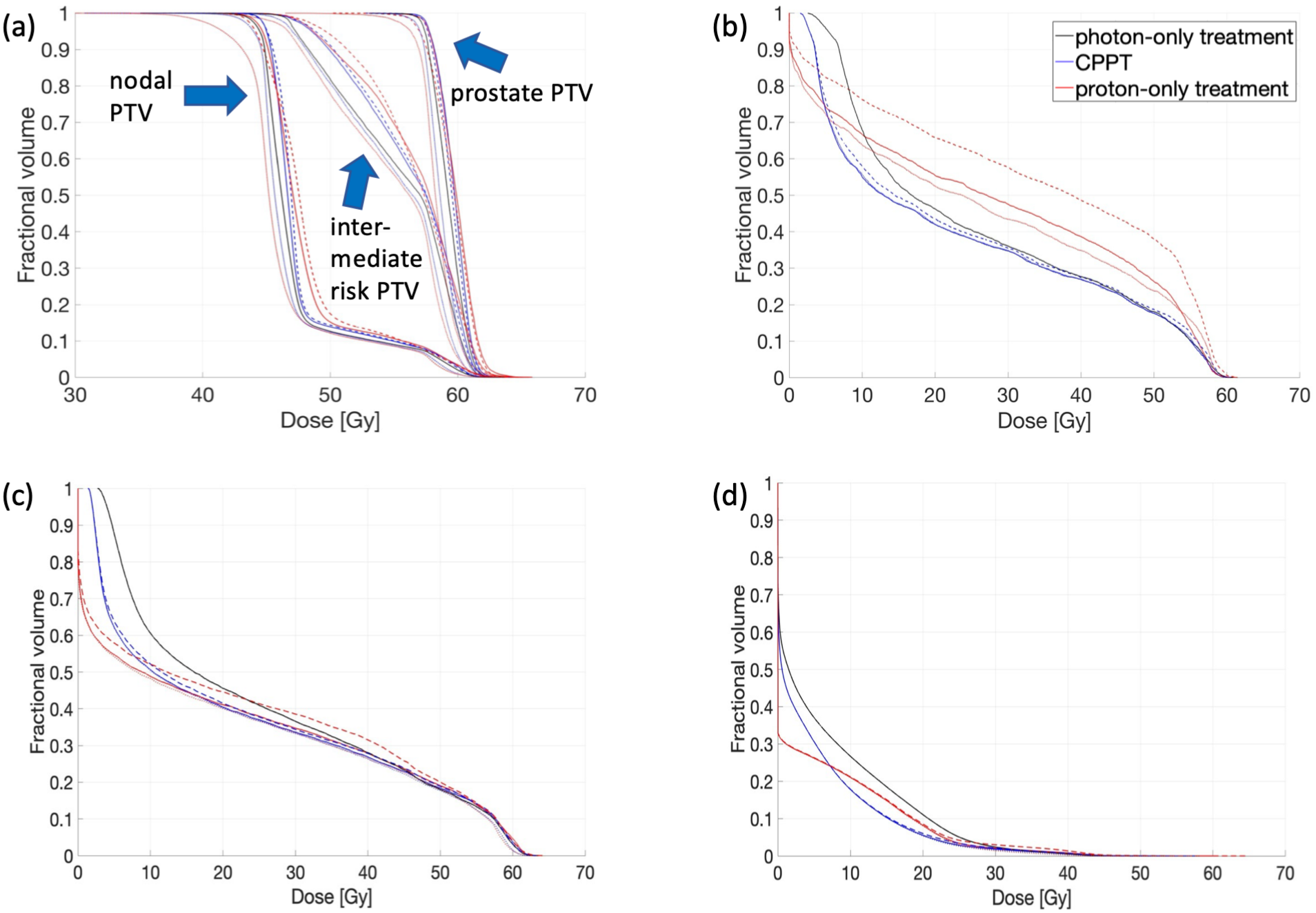
DVH for patient 1 for all PTVs (a), rectum (b), bladder (c) and remaining healthy tissue (d) for the photon-only treatment (black), CPPT (blue) and the proton-only treatment (red) for the nominal (solid line), range overshoot (dashed line) and range undershoot (dotted line) scenario for protons. The nodal PTV includes here the two other PTVs.

Compared to photon-only treatment, CPPT reduces the dose to the bladder, rectum and remaining healthy tissue for slightly improved target coverage in the nominal scenario (Figure 2a, Figure 2c and Figure 3). The reduction of the mean dose is 11% in the bladder, 10% in the rectum and 28% in the remaining healthy tissue when comparing CPPT to photon-only treatment in the nominal scenario (Table 1).

**Table 1:** Mean doses in Gy to the volumes of interest (VOIs) bladder, rectum and remaining healthy tissue (HT) for patient 1 (P1), patient 2 (P2) and patient 3 (P3) for the nominal scenario of photon-only treatment, CPPT and proton-only treatment.

| **VOIs** | **Bladder** |  |  | **Rectum** |  |  | **HT** |  |  |
| **Patients** | **P1** | **P2** | **P3** | **P1** | **P2** | **P3** | **P1** | **P2** | **P3** |
|---|---|---|---|---|---|---|---|---|---|
| **Photon-only treatment** | 24.6 | 14.3 | 25.4 | 25.1 | 15.7 | 16.5 | 6.5 | 5.7 | 7.8 |
| **CPPT** | 21.8 | 9.2 | 21.3 | 22.6 | 11.9 | 12.1 | 4.7 | 4.1 | 5.5 |
| **Proton-only treatment** | 20.8 | 9.2 | 20.8 | 27.8 | 14.6 | 11.6 | 4.7 | 3.6 | 4.8 |

Compared to proton-only treatment, CPPT mostly improves on the rectum dose for the nominal scenario (Figure 2a, Figure 2b, and Figure 3b). To achieve sufficient target coverage with proton-only treatment when accounting for proton range uncertainties, protons must slightly overshoot into the rectum in the nominal scenario. Consequently, a larger volume of the rectum receives high doses exceeding 50 Gy (Figure 3b). This problem can be avoided with CPPT, which reduces the mean dose in the rectum by 19% compared to proton-only treatment for the nominal scenario (Table 1). Interestingly, the integral dose in the remaining healthy tissue for this patient is similar for CPPT and proton-only treatment.

### Robustness against proton range uncertainties

Compared to the proton-only treatment, CPPT provides a higher robustness against proton range uncertainties. Especially the nodal PTV is underdosed in case of proton range undershoot when only protons are used for the treatment (Figure 3a).

For the rectum for patient 1, it can be observed that the dose distribution for CPPT is less affected by proton range uncertainties compared to the proton-only treatment (Figure 3b). The rectum receives more dose in the proton-only treatment, especially in the scenario of proton range overshoot (Figure 3b, dashed line). Since the rectum and the target volumes are abutting, for the proton-only treatment, protons overshoot into the rectum, not only in the proton range overshoot scenario but also in the nominal scenario. This is required to ensure as much target coverage as possible for the proton range undershoot scenario. In CPPT, the target region that is close to the rectum is irradiated with photon beams tangential to the interface of the target volumes and the rectum (Figure 1c). This provides good target coverage and avoids an overshoot of the protons into the rectum.

In the presence of proton range uncertainties, target coverage for CPPT is similar to photon-only treatment for patient 1 (Figure 3a). The dose distributions in the rectum, bladder and remaining healthy tissue for CPPT in the proton range uncertainty scenarios show a sparing of these volumes of interest (VOIs) that is approximately at least as good as for the photon-only treatment (Figure 3 b-d).

### Robustness against setup uncertainties

CPPT shows a similarly robust target coverage for all CTVs as the photon-only treatment (Figure 4a and Figure 4b) in the presence of setup uncertainties for patient 1. A similar observation can be made when comparing CPPT and proton-only treatment (Figure 4a and Figure 4c).

**Figure 4:**
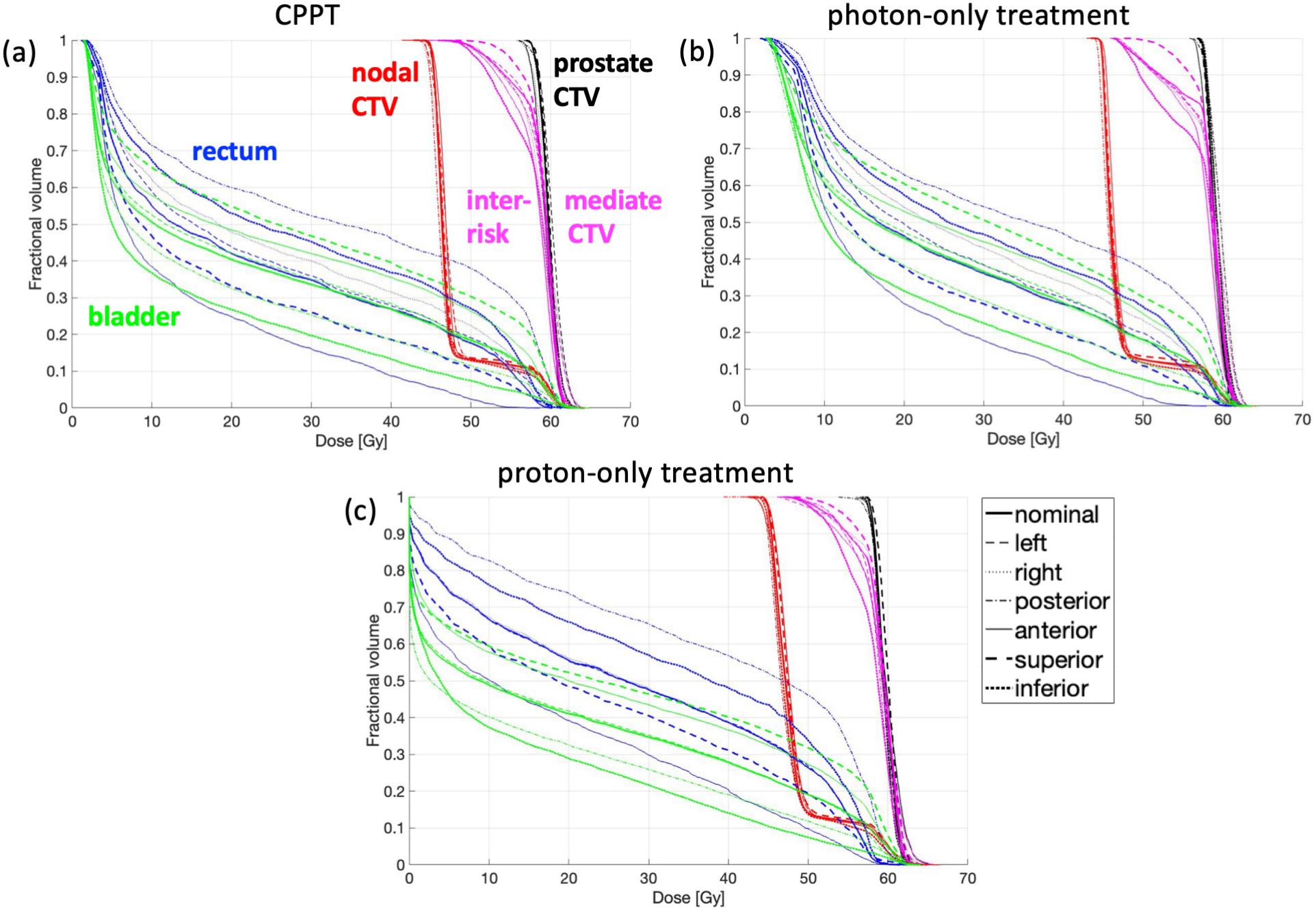
DVHs of the dose distributions for patient 1 for CPPT (a), photon-only treatment (b) and proton-only treatment (c) for the prostate CTV, intermediate risk CTV, nodal CTV, rectum and bladder for the nominal scenario and all setup uncertainty scenarios. The setup uncertainty scenarios are simulated by shifting the isocenter by 5 mm to the left, right, posterior, anterior, superior and inferior direction (legend). The nodal CTV includes here the two other CTVs.

### Evaluation for other patients

Two more prostate cancer patients with elective irradiation of pelvic lymph nodes have been investigated for CPPT with an FBL. More detailed results of patient 2 and patient 3 are shown and described in the Supporting material B and C.

Generally, all three prostate cancer patients benefit from the use of CPPT in terms of a reduction in dose to the main organs at risk, namely the rectum and the bladder, as well as to the remaining healthy tissue, compared with photon-only treatment (Table 1). In addition, CPPT improves robustness against proton range uncertainty scenarios compared with proton-only treatment. For all three patients, a similar use of photon and proton beams is observed, with photon beams delivered from the anterior-posterior direction contributing dose to the nodal CTV and shaping the dose distribution at the interface of prostate and rectum (Figure 1, Figure B.1, Figure C.1).

For all three prostate cancer patients, CPPT counteracts proton range overshoot into the bladder and the rectum compared with proton-only treatment, thereby reducing the proton dose overshoot into these organs at risk (Figure 3 b-c, Figure B.3 b-c and Figure C.3 b-c).

Prostate cancer patients naturally have similar geometries. However, it can be observed that small variations of the anatomy between patients, for instance the position of bladder and rectum relative to the PTVs, influence the contribution of photons and protons in a CPPT treatment plan. For patient 1, the prostate wraps around the rectum (Figure 2d). Consequently, a pronounced proton overshoot into the rectum can be observed for proton-only treatment (Figure 3b). This problem can be mitigated in CPPT by delivering most of the dose with photons near the interface of rectum and prostate. For patient 3, the rectum is less wrapped around by the prostate than for the other two patients (Figure C.1, Figure C.2). Consequently, the proton-only treatment is less sensitive to range overshoot into the rectum compared with patient 1 and patient 2 (Figure C.3b, Table 1), and a larger portion of the prostate dose can be delivered with protons, reducing the photon component. It can be further observed that, for patient 2, the bladder is less exposed to irradiation than for the other two patients (Table 1, Figure B.3 c). A possible explanation might be that the proportion of the bladder covered by the PTVs is smaller for patient 2 than for the other two patients (Figure B.2d).

## Discussion

In this work, we evaluate the potential benefit of CPPT with a horizontal FBL for three advanced stage prostate cancer patients receiving elective irradiation of pelvic lymph nodes. Compared to photon-only treatment, CPPT reduces the mean dose to the bladder, the rectum, and the remaining healthy tissue without compromising target coverage. Compared to proton-only treatment, CPPT improves the robustness of the delivered dose distribution against proton range uncertainties, most notably by counteracting the proton dose overshoot into the rectum and by maintaining the coverage of the PTVs in the proton range undershoot scenario. CPPT with an FBL therefore combines the integral dose reduction of protons in the healthy tissue with the conformity and robustness of photons.

This work on CPPT delivered with an FBL for prostate cancer patients extends a growing body of research work in treatment planning that has investigated this concept across different tumor sites, namely for head and neck cancer, breast cancer and lung cancer ([20], [21], [22], [23]). These prior works have shown the potential of CPPT to improve treatment plan quality compared to the single-modality treatments by making use of the advantages of both modalities. More precisely, CPPT might reduce dose to normal tissues compared to photon-only treatment and improve robustness against proton range uncertainties and dose conformity compared to proton-only treatment. Consistent with these earlier studies, the work presented here shows that CPPT with an FBL also shows dosimetric advantages for prostate cancer patients with elective pelvic lymph node irradiation, compared to single-modality treatments. Thus, the potential of CPPT with an FBL has been demonstrated for some of the most commonly occurring tumor sites worldwide.

Future work on CPPT with an FBL may include a more concrete investigation of how a treatment room containing both an FBL and a LINAC could be effectively designed and operated. This may include the design of the FBL including the placement of beam-modifying devices such as range shifters, aiming for an optimized tradeoff between space requirements and beam quality. Another open question regarding the treatment room design is the optimal inclination angle of the FBL for CPPT. In the present work, the proton beam directions are restricted to the coronal plane, as achievable with a horizontal FBL and couch rotation. Previous work on CPPT with an FBL for breast cancer has shown that for instance an inclined FBL of 45° may have advantages over a horizontal FBL [22]. Also for the prostate cancer patient group, future work could investigate the potential of CPPT with an inclined FBL. This may enable a shorter proton beam path through healthy tissue to the target volumes, particularly due to the geometry of the nodal PTV, and thus a possible additional sparing of the healthy tissue compared to the horizontal FBL. However, robustness against anatomical variation in the abdomen, such as of the bladder, would require further investigations. One of the challenges of a treatment room for CPPT with an FBL is that the fixed inclination angle of the FBL must allow for high-quality treatments for all potential treatment sites. Thus, the choice of the inclination angle is likely to be a compromise, rather than being optimal for any particular anatomical geometry.

CPPT with an FBL can be contrasted with alternative concepts. The main approach to utilizing fixed proton beamlines, which has attracted substantial interest over the past years, is treatment in upright position and rotation of the patient in front of an FBL ([17], [18]). Currently, initial practical experience is being gained with upright treatments as the first commercial systems became available. The obvious advantage of an upright treatment system over CPPT is that no additional photon therapy device might need to be installed in the same room. On the other hand, CPPT with treatment in lying position with standard immobilization devices may have advantages regarding compatibility with standard workflows, e.g. PET or MR images acquired in lying position.

An alternative approach to CPPT can be realized by delivering protons and photons in separate fractions. Gao et al suggested simultaneous optimization of proton and photon beams based on their cumulative physical dose, but with additional objectives that aim for homogeneous photon and proton dose distributions within the target volume, so that the treatment can be split into proton and photon fractions without altering established fractionation schemes [9]. Li et al generalized the approach by introducing an objective to achieve that protons and photons each deliver a fixed proportion of the prescribed dose to all target voxels, where the ratio of proton and photon doses is an additional optimization variable [14]. Future work may compare and combine the two CPPT approaches. First, a combination of the two approaches, where proton fractions are delivered with a horizontal FBL, would investigate the potential of CPPT with proton fractions with an FBL in lying position, even without the need to install a photon device within the same room. However, a treatment room for CPPT with an FBL, without the restriction that each treatment modality individually delivers homogeneous target doses, would generally provide more flexibility in exploiting the complementary advantages of protons and photons and lead to better dose distributions. Second, a treatment room for CPPT with an FBL, where both treatment modalities can be delivered in each fraction (where protons are delivered with an FBL) may be compared to a combination of proton and photon fractions (where protons are delivered using a gantry). This leads to the question regarding the more cost-effective approach for CPPT for increasing access to proton therapy: developing cheaper proton therapy systems using FBLs that may allow for a more widespread implementation, versus building more expensive gantry-based proton therapy systems where only a subset of fractions is delivered with protons.

## Conclusion

The present work investigates combined proton-photon treatments delivered with a horizontal FBL for three patients with high-risk prostate cancer undergoing elective irradiation of pelvic lymph nodes. Compared to photon-only treatment, CPPT lowers the mean dose to the organs at risk and to the remaining healthy tissue while maintaining target coverage. Compared to a proton-only treatment with an FBL, CPPT enhances the robustness of the dose distribution with respect to proton range uncertainties. In other words, CPPT with an FBL combines the lower integral dose in healthy tissue of protons with the conformity and robustness characteristics of photons.

## Data Availability

All data produced in the present study are available upon reasonable request to the authors

## Conflict of Interest Statement

The authors have no relevant conflicts of interest to disclose.

## Acknowledgement Statement

This work was supported by the Swiss Cancer Research foundation under grant KFS-4528-08-2018.

## Supporting material

for the manuscript called ‘Combined proton-photon treatment for prostate cancer with a horizontal fixed proton beamline’

### A. Treatment planning goals

For photons we assume 6 MV beams with a beamlet size of 5 mm. For protons we consider a lateral spot spacing of 5 mm and a longitudinal spot spacing corresponding to 5 mm in water-equivalent range. The spot sizes at the patient surface range from 5 mm sigma for the smallest energy (31.7 MeV) to 2.3 mm sigma for the highest energy (236.1 MeV).

The clinical goals are translated into the following objective function f(**d**) for treatment plan optimization, where the respective volumes are defined in Table A.1.

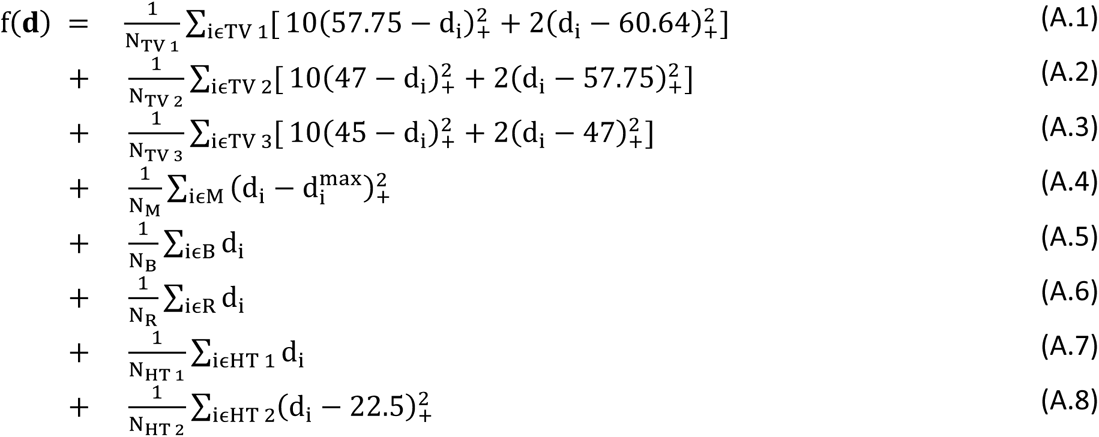

where N_VOI_ represents the total number of the voxels within the respective volume of interest (VOI) and d_i_ represents the dose in Gy in voxel i within this VOI. For the dose conformity objective in Equation (A.4), the maximum allowed dose d_i_^max^ in voxel i is defined as

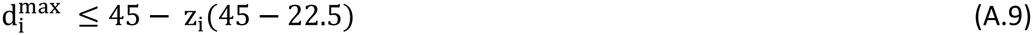

with z_i_ being the distance in cm of a voxel i in the healthy tissue from the planning target volumes (PTVs).

**Table A.1:** Definition of the VOIs and description of the clinical goals used in the objective function f(**d**) for the treatment plan optimization (Equations (A.1)–(A.9)).

| **Equation** | **VOI** | **Definition of VOI** | **Clinical goal** |
|---|---|---|---|
| (A.1) | TV 1 | prostate PTV | The prescribed dose of 57.75 Gy is delivered while penalizing an overdosage of more than 105% of the prescribed dose. |
| (A.2) | TV 2 | intermediate risk PTV without prostate PTV | The prescribed dose of 47 Gy is delivered while penalizing an overdosage of more than the prescription dose of the prostate PTV (57.75 Gy). |
| (A.3) | TV 3 | nodal PTV | The prescribed dose of 45 Gy is delivered while penalizing an overdosage of more than the prescription dose of TV 2 (47 Gy). |
| (A.4) | M | 1 cm isotropic rim of healthy tissue surrounding the PTVs | A linear dose fall-off from the prescription dose of TV 3 (45 Gy) to 22.5 Gy is aimed within a distance of 1 cm from the PTVs for dose conformity. |
| (A.5) | B | Bladder without PTVs | The mean dose is minimized. |
| (A.6) | R | Rectum without PTVs | The mean dose is minimized. |
| (A.7) | HT 1 | Remaining healthy tissue 1: Body without all PTVs, the 1 cm isotropic rim around the PTVs, bladder and rectum. | The mean dose is minimized. |
| (A.8) | HT 2 | Remaining healthy tissue 2: Body without all PTVs and the 1 cm isotropic rim around the PTVs. | Dose which exceeds half of the prescription dose of TV 3 (22.5 Gy) in voxels more than 1 cm from the PTVs in the healthy tissue is penalized. |

### B. Results for patient 2

For patient 2, combined proton-photon treatment (CPPT) shows qualitatively similar features as described for patient 1 (Figure B.1). For example, in the high-dose region, photon beams mainly from the anterior-posterior direction are used at the interface between the rectum and prostate (Figure B.1c). Consequently, less dose at the rectum-PTV interface is delivered by protons, thereby reducing the proton dose deposited beyond the PTV into the rectum in the scenario of a proton range overshoot, compared with the proton-only treatment (Figure B.3b). Also for the nodal PTV, similar characteristics are observed (Figure B.1f).

**Figure B.1:**
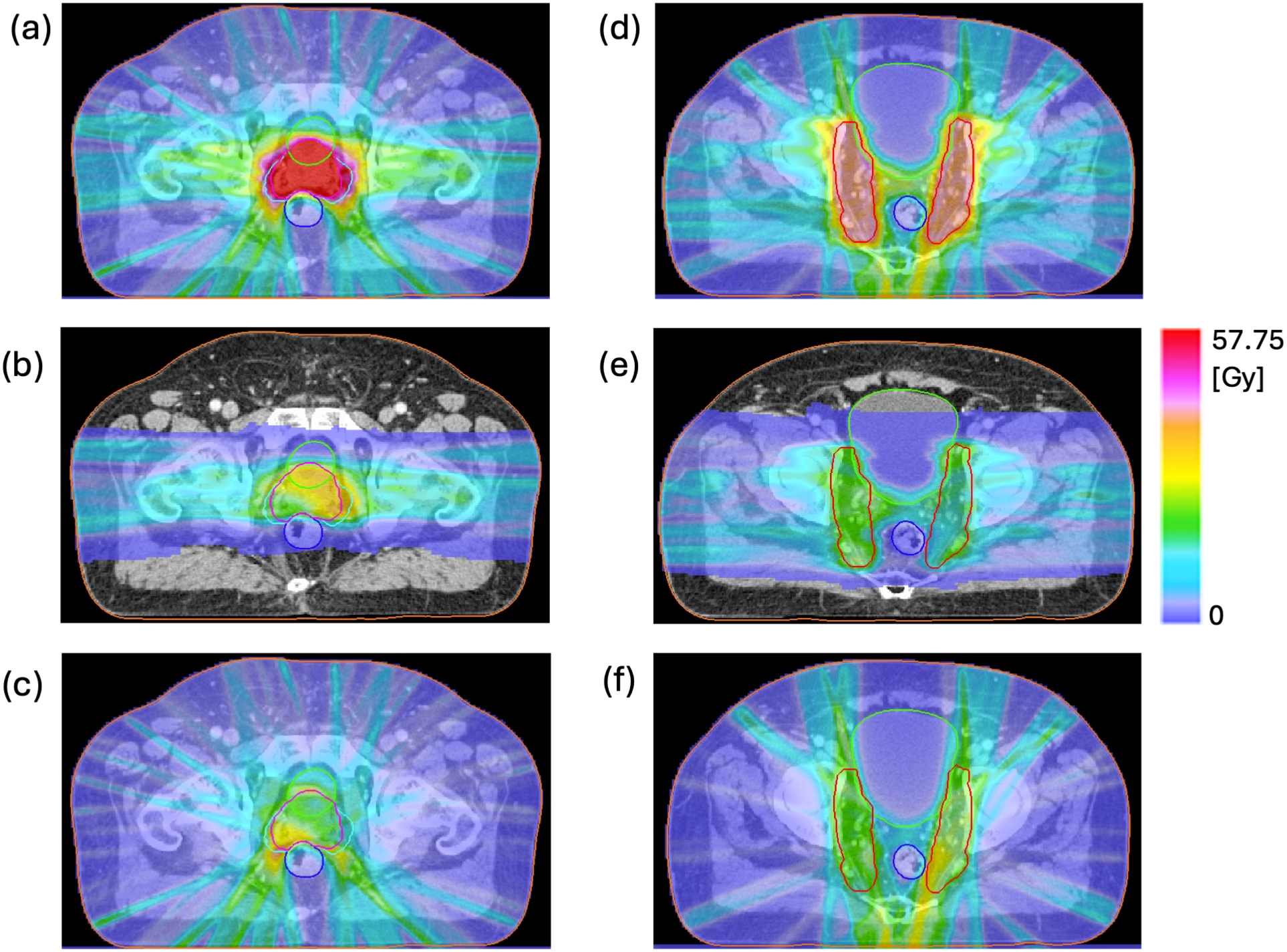
Illustration of CPPT for patient 2 for the nominal scenario in the high dose region (a-c) and the nodal region (d-f): total dose distribution (a, d), proton contribution (b, e) and photon contribution (c, f). The contoured structures are the prostate PTV (magenta), intermediate risk PTV (iceblue), nodal PTV (red), bladder (green), rectum (blue) and body (orange).

Compared with the photon-only treatment, CPPT improves the sparing of the main organs at risk and the remaining healthy tissue for patient 2 (Figure B.2 a and c, Figure B.3 b-d, Table 1). More specifically, improved sparing of the rectum can be observed with CPPT compared with the photon-only treatment (Figure B.3b). For example, the mean dose to the rectum in the nominal scenario is reduced by 24% with CPPT relative to the photon-only treatment (Table 1). Furthermore, CPPT provides better sparing of the bladder than the photon-only treatment (Figure B.3c), with the mean bladder dose in the nominal scenario reduced by 36% with CPPT relative to the photon-only treatment (Table 1).

**Figure B.2:**
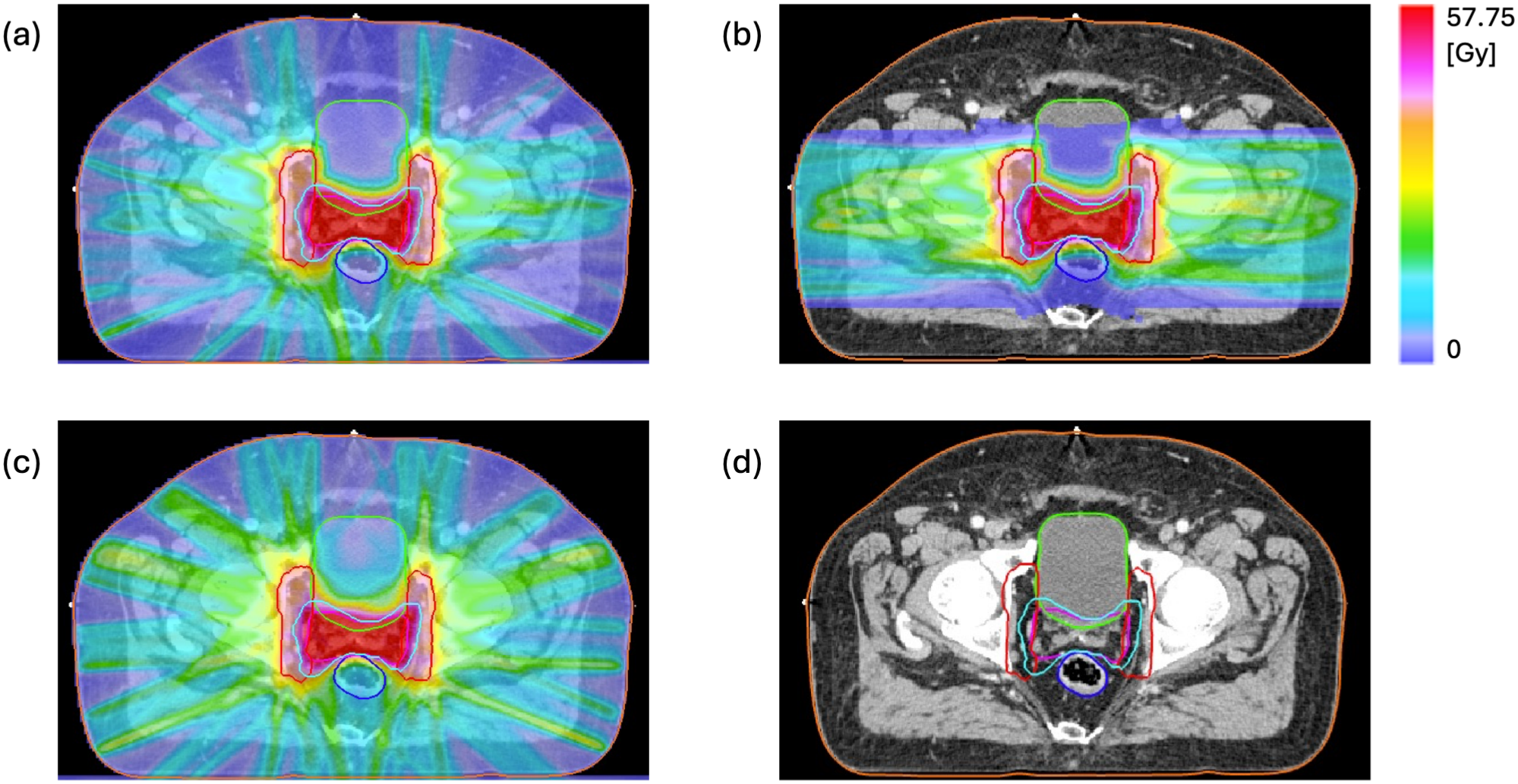
The dose distributions for CPPT (a), proton-only treatment (b) and photon-only treatment (c) are shown for patient 2 in the high dose region, for the nominal scenario. The anatomy of patient 2 is depicted in (d). The contoured structures are the prostate PTV (magenta), intermediate risk PTV (iceblue), nodal PTV (red), bladder (green), rectum (blue) and body (orange).

Compared with the proton-only treatment, CPPT improves the sparing of the rectum, particularly in the scenario of a proton range overshoot (Figure B.2a and b, Figure B.3b, Table 1). The mean dose to the rectum in the nominal scenario is reduced by 18% with CPPT relative to the proton-only treatment (Table 1). By delivering part of the dose with photons at the interface between the PTVs and the rectum, the proton dose overshoot into the rectum is visibly reduced with CPPT compared with the proton-only treatment in the scenario of a proton range overshoot (Figure B.3b). The sparing of the bladder is similar for CPPT and the proton-only treatment in the nominal scenario (Figure B.3c and Table 1). However, in the overshoot scenario, the bladder dose is reduced for CPPT compared with the proton-only treatment (Figure B.3c) because part of the dose at the interface between the PTVs and the bladder is delivered by photons (Figure B.1e and f).

In the proton range undershoot scenario, the proton-only treatment leads to compromised target coverage, for instance for the nodal PTV, which is mitigated through CPPT (Figure B.3a). Concerning the remaining healthy tissue, the proton-only treatment results in a smaller low-dose region than CPPT, whereas CPPT reduces the intermediate-dose region compared with the proton-only treatment (Figure B.3d).

**Figure B.3:**
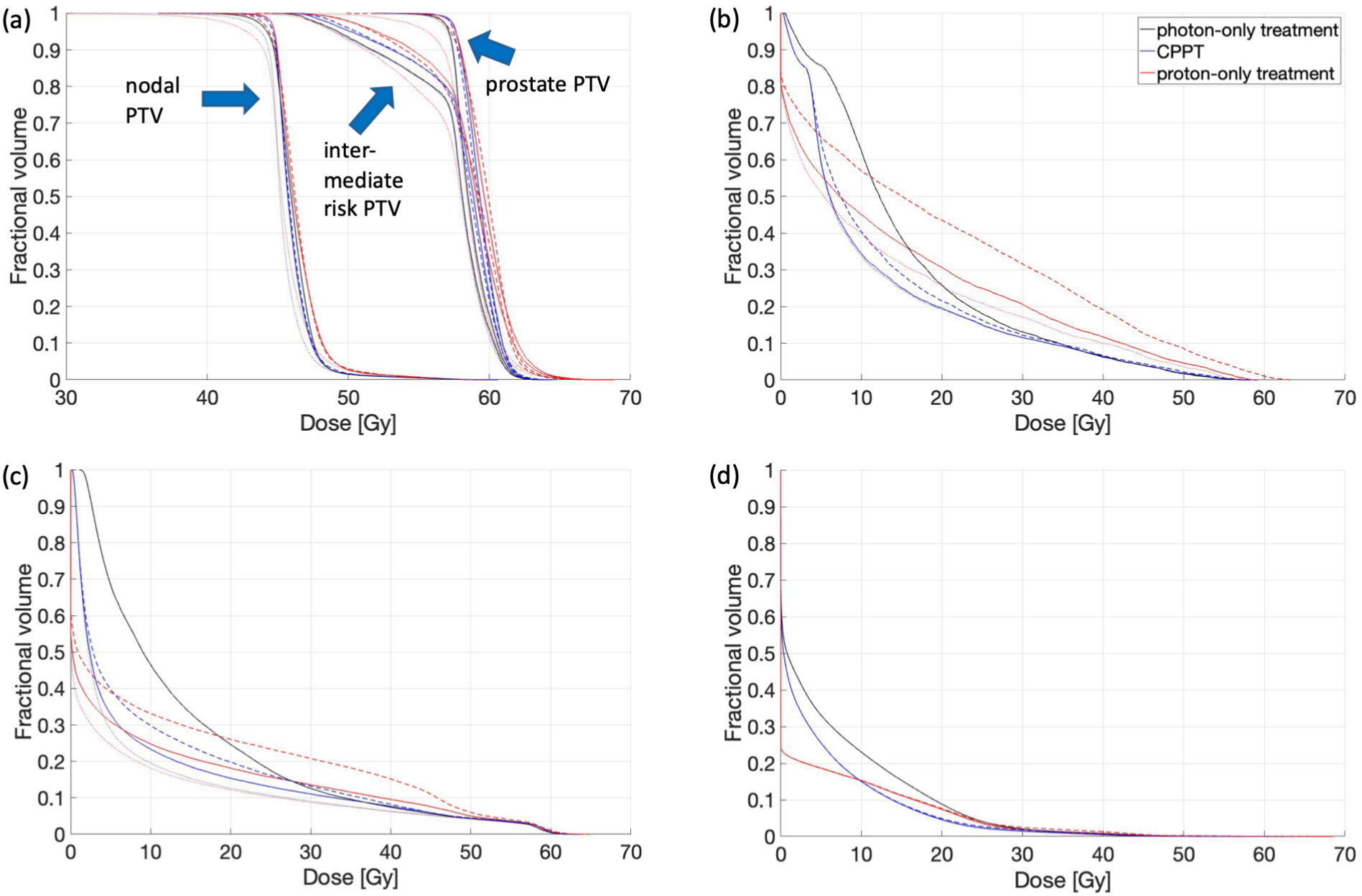
Dose-volume histogram (DVH) for patient 2 for all PTVs (a), rectum (b), bladder (c) and remaining healthy tissue (d) for the photon-only treatment, CPPT and the proton-only treatment and the nominal (solid line), range overshoot (dashed line) and range undershoot (dotted line) scenario for protons.

The dose coverage of the nodal clinical target volume (CTV), the intermediate risk CTV and the prostate CTV are preserved for CPPT and the single-modality treatments in the presence of setup uncertainty scenarios (Figure B.4).

**Figure B.4:**
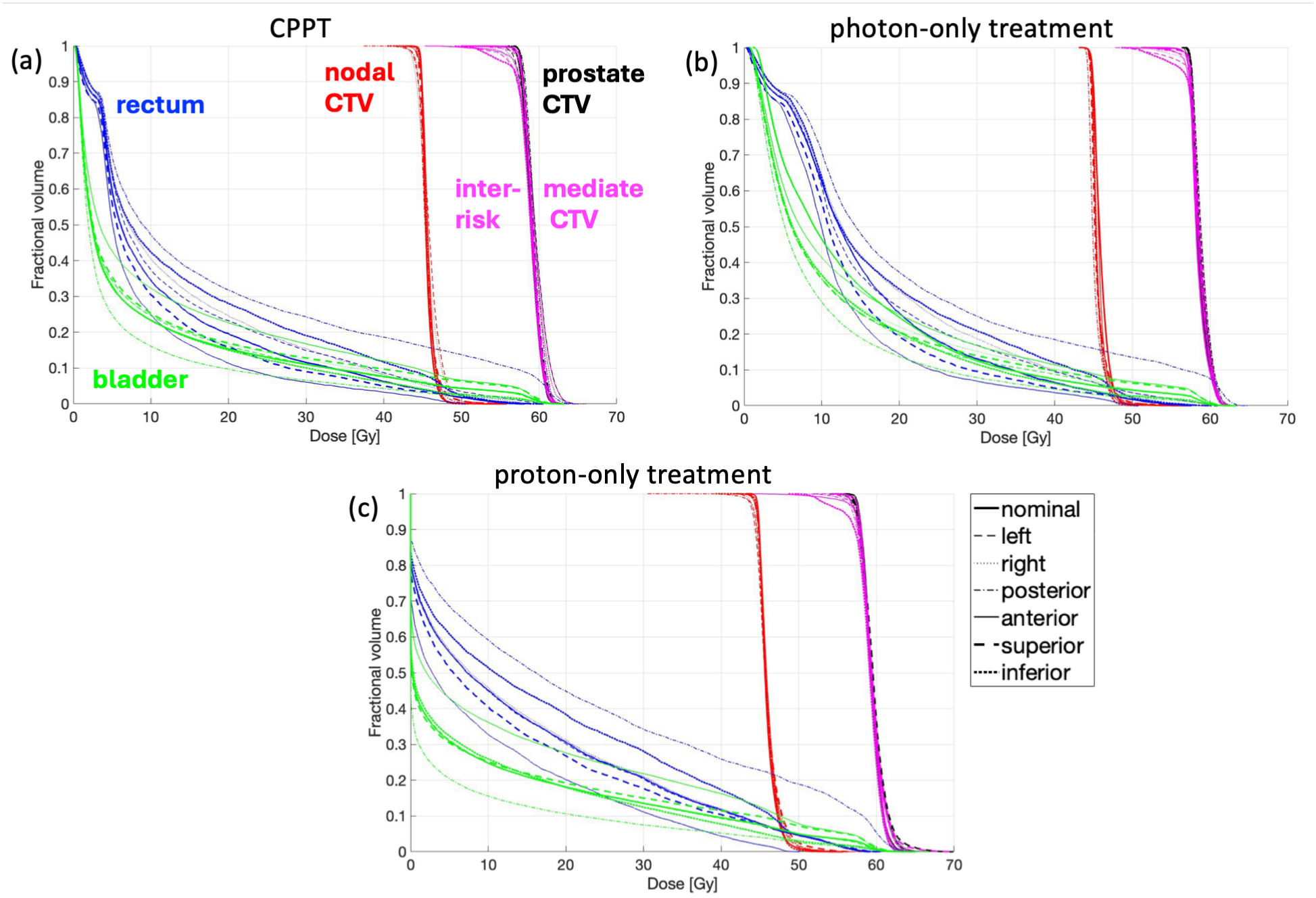
DVHs of the dose distributions for patient 2 for CPPT (a), photon-only treatment (b) and proton-only treatment (c) for the prostate CTV, intermediate risk CTV, nodal CTV, rectum and bladder for the nominal scenario and all setup uncertainty scenarios. The setup uncertainty scenarios are simulated by shifting the isocenter by 5 mm to the left, right, posterior, anterior, superior and inferior direction (legend).

### C. Results for patient 3

For patient 3, similar qualitative features of CPPT are observed as described for patients 1 and 2 (Figure C.1). In the nodal region, the contribution of photons and protons to the target dose is similar (Figure C.1e and f). In the prostate, the relative contribution of protons is higher for patient 3 compared to patients 1 and 2, possibly due to a slightly more favorable geometry. The prostate is less wrapped around the rectum, reducing the problem of proton range overshoot into the rectum.

**Figure C.1:**
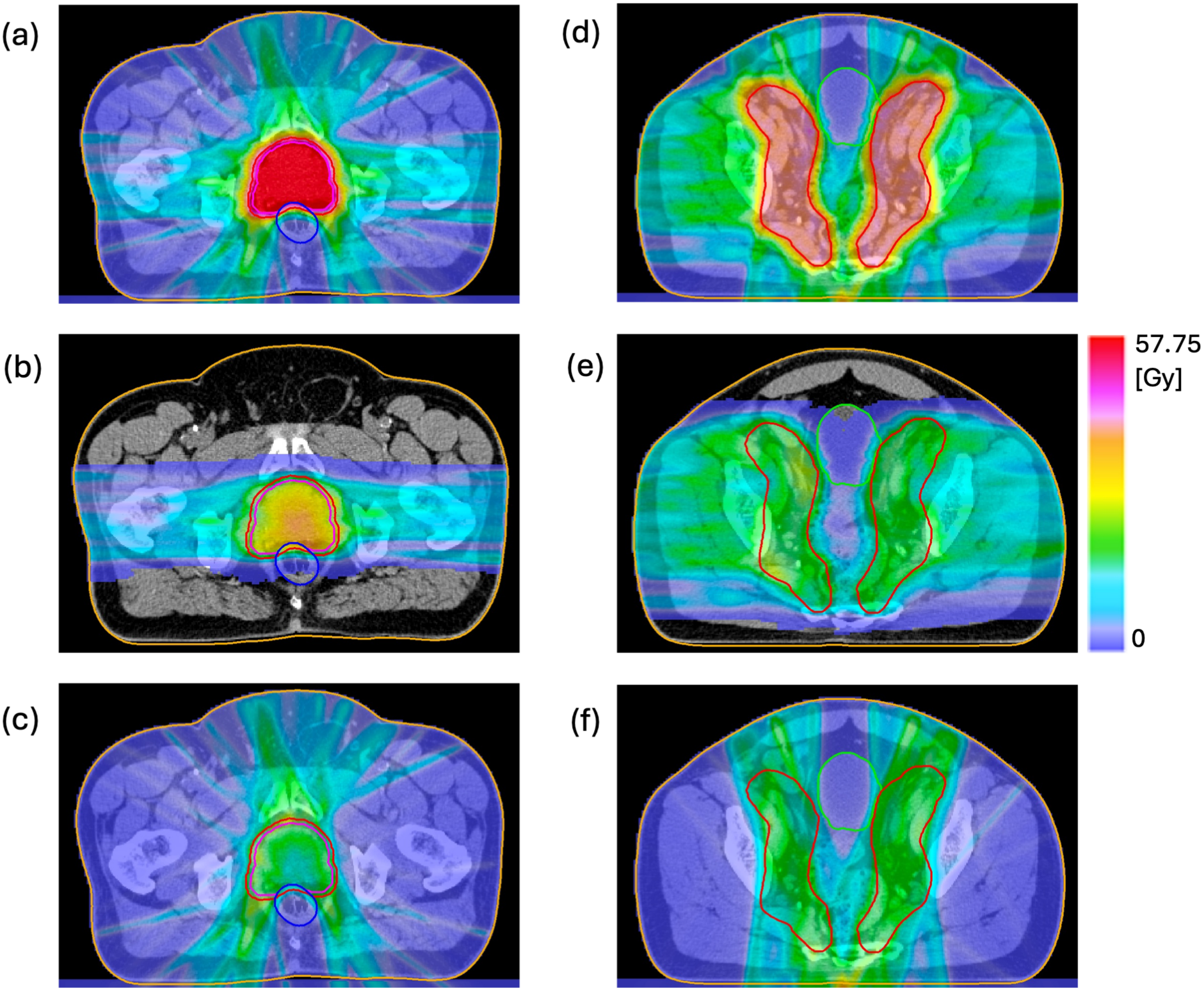
Illustration of CPPT for patient 3 for the nominal scenario in the high dose region (a-c) and the nodal region (d-f): total dose distribution (a, d), proton contribution (b, e) and photon contribution (c, f). The contoured structures are the prostate PTV (magenta), nodal PTV (red), bladder (green), rectum (blue) and body (orange).

Compared to the photon-only treatment, CPPT improves the sparing of the healthy tissue around the PTVs, of the bladder and of the rectum (Figure C.2a and c, Table 1). For instance, a better sparing of the rectum can be observed for CPPT especially concerning the low and intermediate dose region. The mean dose of the rectum in the nominal scenario is reduced by 27% with CPPT, with respect to photon-only treatment (Table 1). Moreover, CPPT allows for a better sparing of the bladder compared to the photon-only treatment (Figure C.3c), with a mean dose reduction of the bladder in the nominal scenario by 16% with CPPT with respect to the photon-only treatment (Table 1). Compared to photon-only treatment, CPPT and proton-only treatment better spare the remaining healthy tissue (Table 1).

**Figure C.2:**
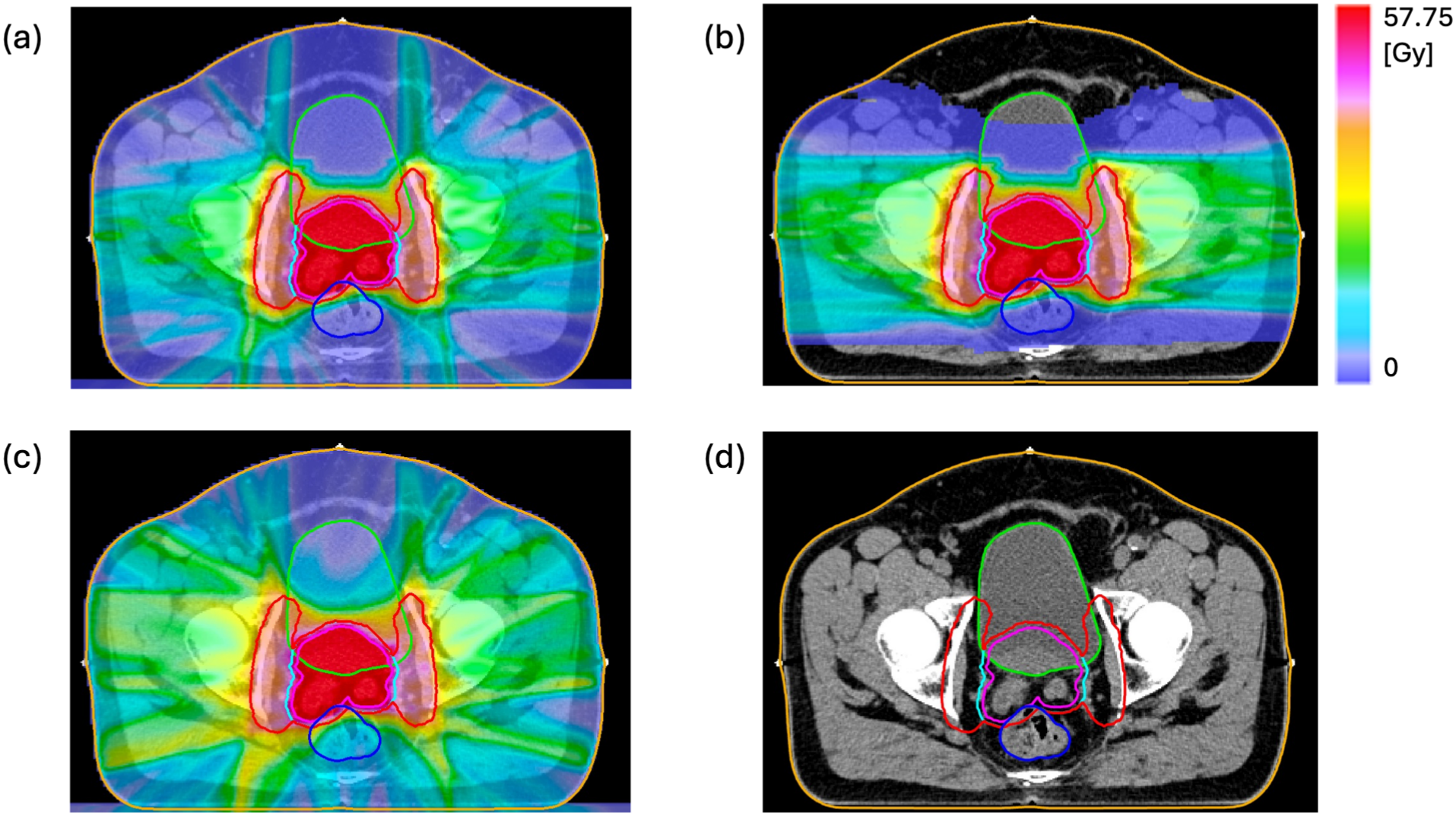
The dose distributions for CPPT (a), proton-only treatment (b) and photon-only treatment (c) are shown for patient 3 for the nominal scenario. The anatomy of patient 3 showing all 3 PTVs is depicted in (d). The contoured structures are the prostate PTV (magenta), intermediate risk PTV (iceblue), nodal PTV (red), bladder (green), rectum (blue) and body (orange).

The coverage of the PTVs is slightly improved for CPPT in the nominal scenario compared to photon-only treatment by increasing the fractional volume of each PTV receiving the prescription dose. The nodal PTV and the prostate PTV are underdosed especially for the proton-only treatment in the proton range undershoot scenario for patient 3 (Figure C.3a).

Compared to the proton-only treatment, the mean dose of the rectum in the nominal scenario is slightly higher for CPPT (Table 1). However, the proton-only treatment delivers a bit more dose in the high dose region to the rectum compared to CPPT, especially in the proton range overshoot scenario (Figure C.3b). More precisely, CPPT slightly reduces the high dose region in the rectum by decreasing the overshoot of protons into the rectum with the use of photon beams at the interface of the PTVs and the rectum (Figure C.2a and b). Similar observations are made for the bladder. Concerning the remaining healthy tissue, for the proton-only treatment the low dose region is reduced compared to CPPT, whereas the intermediate dose region is reduced with CPPT compared to proton-only treatment (Figure C.3d).

**Figure C.3:**
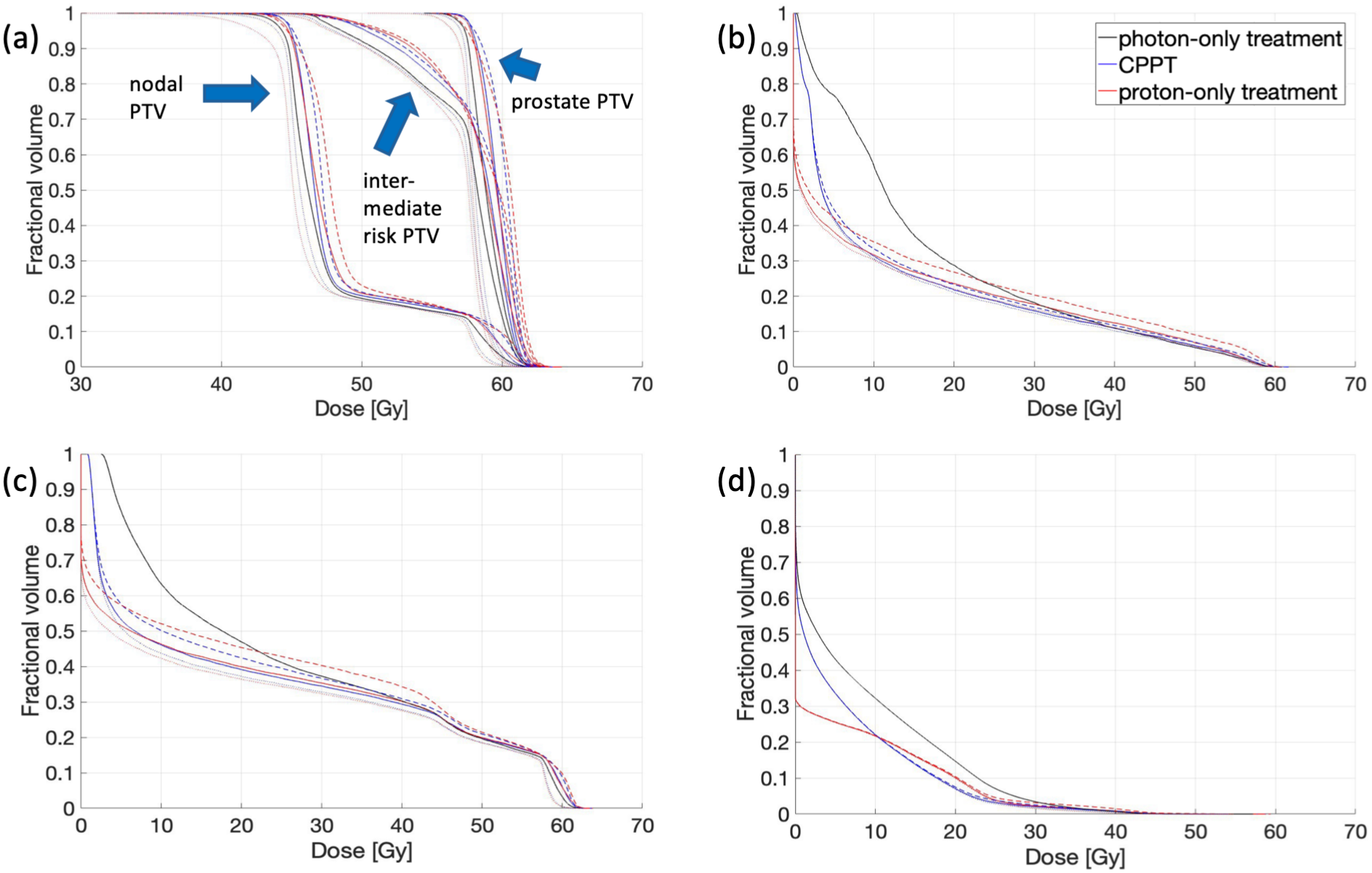
DVH for patient 3 for all PTVs (a), rectum (b), bladder (c) and remaining healthy tissue (d) for the photon-only treatment, CPPT and the proton-only treatment and the nominal (solid line), range overshoot (dashed line) and range undershoot (dotted line) scenario for protons. The nodal PTV includes here the two other PTVs.

The dose coverage of the nodal CTV, the intermediate risk CTV and the prostate CTV for patient 3 are preserved also in the presence of setup uncertainty scenarios (Figure C.4).

**Figure C.4:**
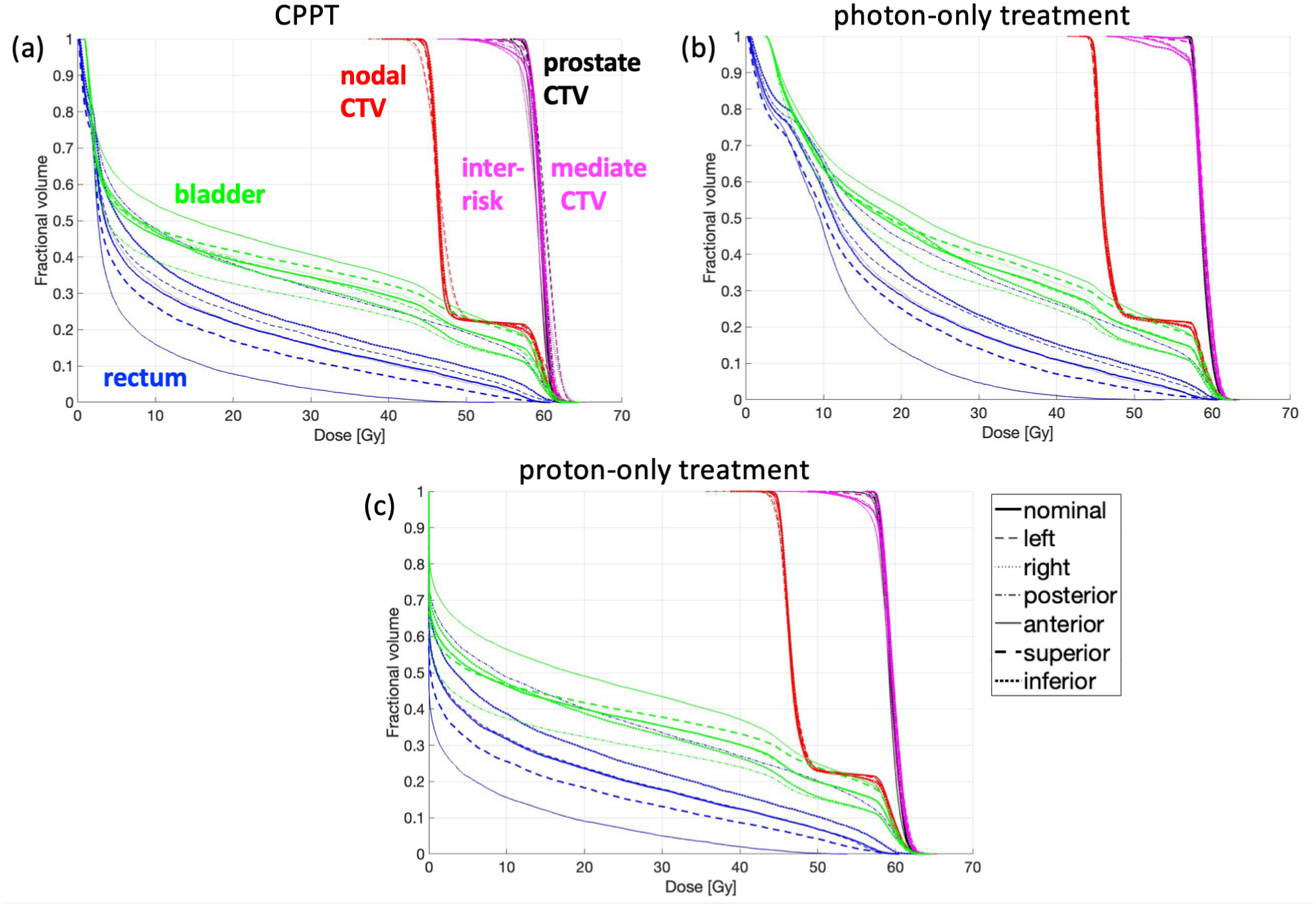
DVHs of the dose distributions for patient 3 for CPPT (a), photon-only treatment (b) and proton-only treatment (c) for the prostate CTV, intermediate risk CTV, nodal CTV, rectum and bladder for the nominal scenario and all setup uncertainty scenarios. The setup uncertainty scenarios are simulated by shifting the isocenter by 5 mm to the left, right, posterior, anterior, superior and inferior direction (legend). The nodal CTV includes here the two other CTVs.

## Notes

### Competing Interest Statement

The authors have declared no competing interest.

### Author Declarations

The study was approved by the ethics committee of the Kanton Zurich, Switzerland under BASEC number 2017-01558.

